# Timing of Japanese Encephalitis Virus Infection in Sentinel Pigs, Temperature, and Human Disease, Japan, 1999–2026

**DOI:** 10.64898/2026.12.22.26371305

**Authors:** Satoshi Kutsuna

## Abstract

**Introduction:** Climate warming is expected to advance Japanese encephalitis virus (JEV) transmission, but long-term evidence from amplifying hosts is scarce. We examined whether the timing of JEV infection in sentinel pigs (*Sus scrofa domesticus*) in Japan changed during 1999–2026, how much of any change corresponded to warming, and how pig infection related to human Japanese encephalitis.

**Methods:** We reconstructed national sentinel pig hemagglutination-inhibition surveillance (99,690 pigs, 40 prefectures) and fitted a preregistered hierarchical Bayesian latent-curve model that accounted for changing sampling windows. Outcomes were the date modeled seroprevalence reached 50% (D50), late-season infection intensity, and detection in northern prefectures. Distributed-lag temperature models with g-computation estimated the change corresponding to warming. Human cases (1999–2025) were related to pig infection intensity with negative binomial models, and predictive value was evaluated retrospectively.

**Results:** D50 showed no clear temporal change (−1.6 days/decade, 95% uncertainty interval −8.5 to 5.7); advances up to ≈8 days/decade remained compatible. The change corresponding to warming (≈0.5°C/decade) was a small advance (−1.4 days/decade, −3.1 to −0.03). D50 was right-censored in most northern and eastern prefecture-years and, as simulation showed, reflects infection intensity as well as seasonal phase. Detection of seropositive pigs declined in surveyed northern prefectures (odds ratio per decade 0.34, 95% CI 0.21–0.54). Human incidence rose with prefecture-level pig infection intensity (rate ratio 8.7 per interquartile range, 95% credible interval 3.7–20.2), whereas within-prefecture year-to-year associations were imprecise. Pig data available by August 10 did not improve prediction of later human cases beyond previous incidence and temperature (area under the curve 0.68 vs. 0.73).

**Conclusions:** Sentinel pig surveillance in Japan provides no clear evidence of earlier JEV amplification despite warming, but it maps where human risk concentrates. Its value for short-term warning is limited in its current form, and threshold-based serosurveillance timing measures should be interpreted alongside infection intensity.

## Introduction

Japanese encephalitis (JE) remains the leading cause of vaccine-preventable viral encephalitis in Asia, with an estimated 68,000 cases annually (Campbell et al., 2011). Japanese encephalitis virus (JEV) circulates between *Culex* mosquitoes, principally *Culex tritaeniorhynchus*, and ardeid birds, and is amplified in domestic pigs (*Sus scrofa domesticus*); humans are dead-end hosts (Mansfield et al., 2017; van den Hurk et al., 2009). Because mosquito development, biting, and extrinsic incubation accelerate with temperature up to an optimum (Mordecai et al., 2019), warming has been predicted to lengthen JEV transmission seasons and extend their range poleward (Le Flohic et al., 2013). The emergence of JE across mainland Australia in 2022 illustrated how quickly the virus can occupy new territory (Furuya-Kanamori et al., 2022).

Since the 1960s, Japan’s National Epidemiological Surveillance of Vaccine-Preventable Diseases has measured JEV hemagglutination-inhibition (HI) antibodies in slaughter-age pigs, which are born after the previous season and seroconvert within weeks of infection (Japan Institute for Health Security, 2026; Konno et al., 1966). In Kumamoto, 1965–1983, the date on which 50% of pigs became seropositive was related to temperature and human cases and was delayed over time, partly for nonclimatic reasons (Ogata et al., 1986), and national data from 1969–2000 showed region-specific associations between precipitation and pig seropositivity (Kurane et al., 2013). Human JE in Japan declined to fewer than 10 notified cases per year after vaccination and changes in pig husbandry, but cases continue, mostly among older adults (Arai et al., 2008) in western Japan (Japan Institute for Health Security, 2026).

We extended this work by integrating national pig surveillance data for 1999–2026, a period of marked warming, and by evaluating, within 1 preregistered framework, the seasonal timing of pig infection while accounting for changing observation windows, the change attributable to warming, the association with human JE, and predictive value in retrospective evaluation.

## Materials and Methods

### Study design and registration

This was a national ecologic panel study. The protocol was registered on the Open Science Framework on October 21, 2026, before any outcome model was fitted (https://osf.io/zh2w7); before registration, data had been extracted and an identifiability simulation run on the actual survey design. Implementation clarifications were recorded before the affected model was fitted; analyses added after results were seen are labeled post hoc (Supplementary Table S1). Reporting follows STROBE (von Elm et al., 2007). The study used only publicly available, aggregate, nonidentifiable data, and ethics review was not required.

### Data sources

From the surveillance annual reports (fiscal years 2003–2022) and rapid bulletins (1999–2002 and 2023–2026; 2026 data through late September), we extracted for each prefecture and sampling occasion the number of pigs tested and the number HI-positive (titer ≥1:10), aggregated into 10-day periods on a standardized seasonal time scale (Supplementary Appendix). For 1999–2002, 386 records reported only the percentage positive; counts were back-calculated.

Human JE notifications for 2003–2023 came from the national annual reports (onset date for 40 cases and onset month for 65). For 1999–2002 and 2024–2026, counts by reporting prefecture and report weeks came from the Infectious Diseases Weekly Report (Supplementary Table S8). Because an estimated place of infection was recorded for only 10 of 105 annual-report cases, cases were located by reporting prefecture. Human data for 2026 extended only to week 27, so primary human-case analyses cover 1999–2025. Temperature, livestock statistics, population, age-specific neutralizing-antibody seroprevalence, and classical swine fever (CSF) outbreaks (Postel et al., 2019) are described in the Supplementary Appendix.

### Pig infection model and timing outcomes

We fitted a hierarchical Bayesian binomial model to HI-positive counts in each prefecture × year × 10-day cell (Supplementary Appendix). The logit seroprevalence comprised a region-specific natural cubic spline in seasonal time, a linear year term, prefecture-year covariates, a BYM2 spatial prefecture effect (Riebler et al., 2016), an exchangeable year effect, a within-season first-order autoregressive (AR1) term, and an observation-level random effect. Year-to-year shifts common to a season are captured by the year effect and, in the temperature model, by temperature; the AR1 and observation-level terms were intended to absorb short-term sampling variation (for example, batch effects of slaughter lots) and were excluded from the structural curve used to derive outcomes. Because they could also absorb genuine within-season variation, we repeated the derivation including the AR1 term.

From 1,000 posterior draws we derived, for each prefecture-year, the first day on which the structural curve reached 50% (D50, primary) and 10% (D10), and the curve value in late September (C, a season-intensity index). D50 was left-censored, observed, or right-censored according to whether 50% was reached before, within, or not within the sampling window. For each draw, the D50 trend was estimated by interval-censored normal regression with prefecture fixed effects (penalized maximum likelihood) and year-clustered standard errors; draw-specific estimates and variances were pooled as a normal mixture, in the spirit of Rubin’s rules (Rubin, 1987), and summarized as a 95% uncertainty interval (UI). The first detection of any HI-positive pig was analyzed with an interval-censored discrete-time hazard model. For northern Japan (9 surveyed prefectures in Hokkaido, Tohoku, and Hokuriku), annual detection of ≥1 HI-positive pig was modeled with prefecture fixed-effects logistic regression, with and without adjustment for the number of pigs tested and the number and timing of sampling periods.

Because right-censoring conflates late arrival with failure to reach 50%, we performed post hoc a 2-part analysis (probability of reaching 50%, and timing among seasons that did) and analyses restricted to western Japan. Because D50 depends on season intensity as well as phase, we also explored a phase-shift model and simulated the D50 procedure under a horizontal shift, an intensity decline, or both (Supplementary Appendix).

### Temperature

Each prefecture’s 10-day temperature deviation was decomposed into a linear trend (the warming component) and residual fluctuations. Model B added a distributed-lag term (lags 0–5 periods, ≈0–8 weeks) for the fluctuations alongside the linear year term (Gasparrini et al., 2010). The change corresponding to warming was estimated by g-computation (Robins, 1986), comparing within each draw the D50 trend under observed temperatures with that under a counterfactual series holding the warming component at its 1999–2003 level; the variance accounted for the covariance of the 2 trends. This assumes that responses to short-term fluctuations apply to long-term warming and does not account for precipitation or other weather factors.

### Human cases

Prefecture-year counts of domestically acquired JE were modeled with a hierarchical negative binomial model with the susceptible population as offset (population by age × [1 − national age-specific seroprevalence]), C, and prefecture and year effects, fitted to 20 posterior draws of C. The primary analysis covered surveyed prefecture-years in 1999–2025. To separate geographic from temporal contrasts (post hoc), we entered the prefecture mean of C and the annual deviation from that mean as separate terms. A secondary exposure was the structural curve value in late August, the period preceding the median estimated infection date.

### Lead time and prediction

Infection dates were estimated as onset minus 10 days (the 15th of the month when only the month was known; report-week midpoints for weekly-report cases). We report the biological interval from D50 or D10 minus 7 days to infection and the available warning time from the end of the first sampled period with observed seroprevalence ≥50% (or ≥10%), plus a 7-day reporting delay, to onset, computed on calendar dates for 100 cases in surveyed prefecture-years.

For prediction (revised post hoc), we performed a retrospective rolling-origin evaluation at August 10, assuming pig samples through July 31 had been reported. The outcome was ≥1 case with onset in September or later. Pig indicators were cumulative seroprevalence, whether any period reached 10%, and whether no pigs had been tested by July 31. We compared a constant model, a model with previous incidence and June–July temperature, and the same model plus pig indicators (2006–2025; each year predicted from previous years), with prefecture-cluster bootstrap intervals. Sensitivity analyses restricted evaluation to 2006–2023 and assumed a 20-day reporting delay.

### Computation

Models were fitted in PyMC with the No-U-Turn sampler (Abril-Pla et al., 2023; Hoffman and Gelman, 2014) using 4 chains and prespecified convergence criteria (rank-normalized R̂ <1.01, bulk effective sample size >400, no divergences) (Vehtari et al., 2021). Prespecified sensitivity analyses addressed the observation window, period, HI threshold, CSF, husbandry covariates, back-calculated counts, spatial structure, temperature metric, and the human-case model (Supplementary Table S2).

## Results

### Data

The dataset comprised 99,690 pigs (22,901 HI-positive) in 6,091 prefecture × 10-day cells from 863 prefecture-years in 40 prefectures. During 1999–2025, 143 domestically acquired human cases were notified, 102 in surveyed prefecture-years.

### Estimated changes in seasonal timing

The estimated trend in D50 was −1.6 days/decade (95% UI −8.5 to 5.7) and that in D10 was −0.3 days/decade (−7.2 to 6.8); late-season intensity C showed no trend (+0.02 logits/decade, −0.40 to 0.44) (Table 1). Thus, no clear temporal change was detected, but the interval for D50 is compatible with an advance of up to ≈8.5 days/decade (≈23 days over 27 years) as well as a delay of ≈6 days/decade.

**Table 1.** Estimates for timing, intensity, temperature, and detection of Japanese encephalitis virus infection in sentinel pigs, Japan, 1999–2026†.

| Estimand | Estimate (95% interval) |
|---|---|
| **Timing (Model A; 95% UI)** |  |
| Trend in D50, days/decade | −1.6 (−8.5 to 5.7) |
| Trend in D10, days/decade | −0.3 (−7.2 to 6.8) |
| Trend in D50, western Japan only, days/decade‡ | −1.9 (−8.8 to 5.3) |
| Trend in first detection (Y1), days/decade | +18 (0 to 51) |
| **Intensity (95% UI)** |  |
| Trend in late-September index C, logits/decade | +0.02 (−0.40 to 0.44) |
| **Temperature (Model B)** |  |
| Sustained 1°C fluctuation, logits, mean temperature (95% CrI) | 0.20 (0.02 to 0.40) |
| Sustained 1°C fluctuation, logits, minimum temperature (95% CrI) | 0.28 (0.07 to 0.48) |
| Change in D50 corresponding to warming, days/decade (95% UI)§ | −1.4 (−3.1 to −0.03) |
| Change in D10 corresponding to warming, days/decade (95% UI)§ | −1.5 (−3.2 to −0.02) |
| **Detection in surveyed northern prefectures (95% CI)¶** |  |
| Odds ratio per decade, ≥1 HI-positive pig | 0.34 (0.21 to 0.54) |
| Adjusted for pigs tested and number and timing of sampling periods | 0.36 (0.20 to 0.65) |
| Restricted to 1999–2017 | 0.48 (0.27 to 0.85) |
| Excluding 10 prefectures with largest decline in pig farms | 0.55 (0.32 to 0.93) |

†D50 and D10, first day on which the structural seroprevalence curve reached 50% and 10%; negative values indicate earlier timing. UI, uncertainty interval from posterior draws pooled using a normal mixture; CrI, credible interval; CI, confidence interval; HI, hemagglutination inhibition. ‡Post hoc. Western Japan, Kinki–Chugoku–Shikoku and Kyushu–Okinawa. §Within-draw variance of the difference between observed and counterfactual trends accounts for their covariance; quantiles computed from the normal-mixture distribution. ¶Prefecture fixed-effects logistic regression with year-clustered CIs; 9 prefectures (5 after exclusion).

D50 was right-censored in 64% of prefecture-years: in all prefecture-years in Hokkaido–Tohoku and 93%–98% in Kanto–Hokuriku–Chubu, whereas in western Japan it was observed within the window in 40%–66% (Supplementary Table S3). Timing information therefore came mainly from western Japan; excluding prefectures with D50 censored in every year gave −0.7 vs −1.3 days/decade in the same 200 draws. The 2-part analysis found no trend in the probability of reaching 50% (−1.1 percentage points/decade, 95% UI −6.7 to 4.1); among seasons that reached 50%, the D50 trend was −1.6 days/decade (−8.7 to 4.6). Restricted to western Japan, it was −1.9 days/decade (−8.8 to 5.3) (Supplementary Table S5). In simulations, the estimated D50 trend tracked a reference trend (mean error −0.1 to 0.7 days/decade without intensity decline) but underestimated it when an advance and an intensity decline coexisted (−2.4); with no change, the interval excluded zero in 8% of replicates, and a horizontal advance of 5 days/decade was detected in 64%. An intensity decline of ≈33%/decade without horizontal shift delayed D50 by ≈16 days/decade, showing that D50 reflects intensity as well as phase (Supplementary Table S4). The exploratory phase-shift model was weakly identified.

All prespecified sensitivity analyses gave D50 intervals including zero (point estimates −2.1 to +4.0 days/decade; Figure 1A; Supplementary Table S2). The first detection of any seropositive pig tended to occur later (+18 days/decade, 95% UI 0 to 51). In posterior predictive checks, observed seroprevalence was within the predictive range in central and western Japan, but the model overpredicted seroprevalence in Hokkaido–Tohoku in later years (2018–2026: 0.2% observed vs 3.2% predicted) (Supplementary Table S7).

**Figure 1.**
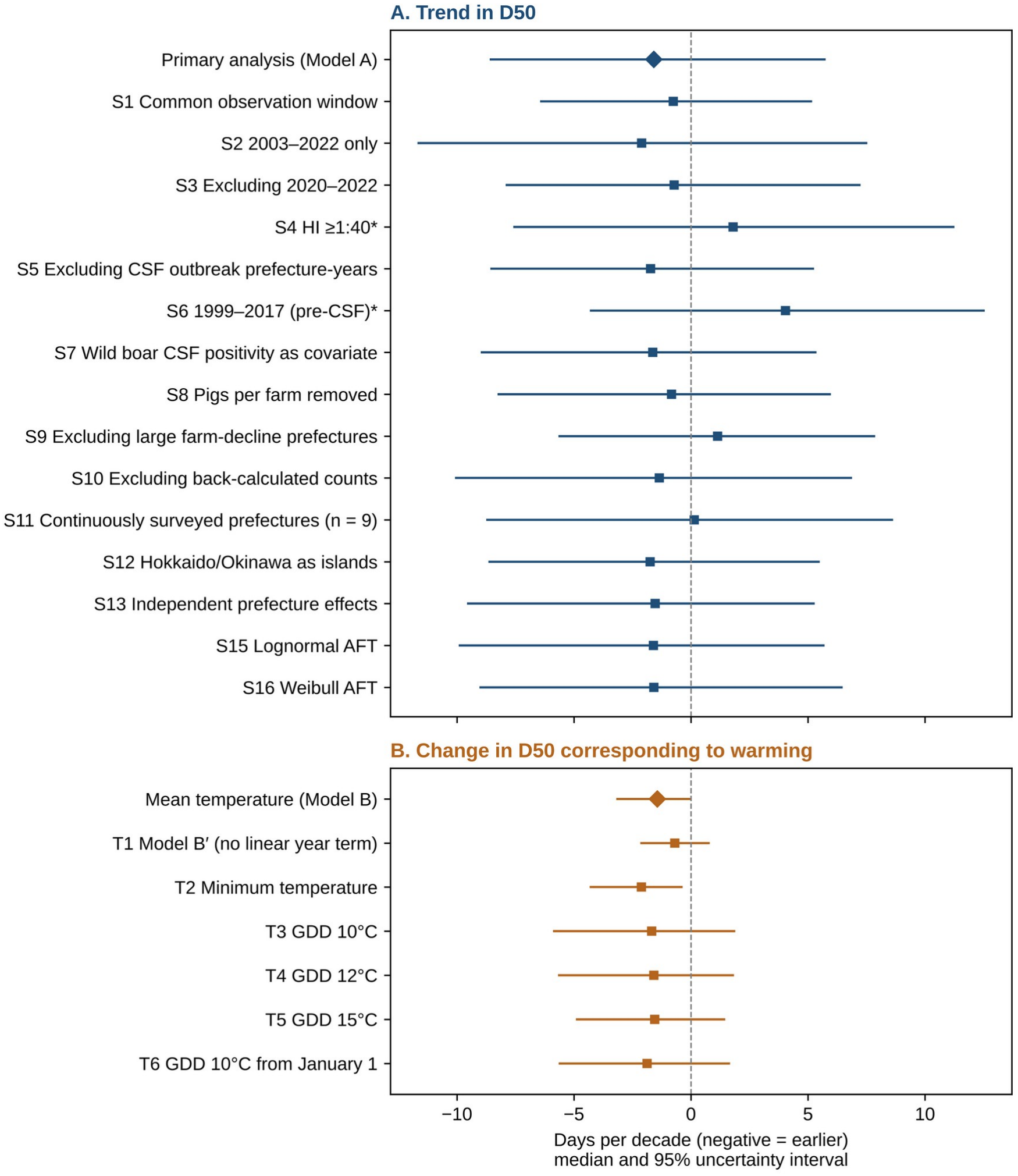
Estimated trends in the seasonal timing of Japanese encephalitis virus infection in sentinel pigs, Japan, 1999–2026. A) Trend in the date on which modeled seroprevalence reached 50% (D50) in the primary analysis and prespecified sensitivity analyses (identifiers as in Supplementary Table S2). B) Change in D50 corresponding to the warming component, estimated by g-computation under 7 temperature definitions (within-draw variance of the observed–counterfactual difference accounts for covariance). Points are medians and lines 95% uncertainty intervals (posterior draws combined with within-draw sampling variance); negative values indicate earlier timing. Diamonds indicate primary analyses. *R̂ for 2 variance components was 1.012 (HI ≥1:40) and 1.014 (1999–2017), slightly above the 1.01 criterion (Supplementary Table S2). AFT, accelerated failure time; CSF, classical swine fever; GDD, growing degree-days; HI, hemagglutination inhibition.

### Temperature and change corresponding to warming

Seasonal (June–September) temperature rose by ≈0.5°C/decade. A sustained 1°C increase in short-term temperature fluctuation was associated with an increase of 0.20 in logit seroprevalence (95% credible interval [CrI] 0.02 to 0.40), concentrated 3–6 weeks after exposure, and of 0.28 (0.07 to 0.48) for minimum temperature; without the year term, the coefficient was 0.10 (−0.09 to 0.29). The change in D50 corresponding to warming was −1.4 days/decade (95% UI −3.1 to −0.03) and that in D10 −1.5 days/decade (−3.2 to −0.02), with upper limits close to zero. Across 7 temperature definitions, point estimates ranged from −0.7 to −2.1 days/decade; intervals excluded zero for mean and minimum temperature but not for the model without the year term or for growing degree-days (Figure 1B; Supplementary Table S2D). These intervals mainly reflect uncertainty in the temperature coefficients.

### Detection of seropositive pigs in northern Japan

In surveyed northern prefectures, the proportion with ≥1 HI-positive pig declined from ≈80% around 2000 to ≈30% in 2018–2026 (odds ratio per decade 0.34, 95% CI 0.21 to 0.54). The decline persisted after adjustment for pigs tested (0.43, 0.26 to 0.72) and sampling periods (0.36, 0.20 to 0.65) and in 1999–2017 (0.48, 0.27 to 0.85), but was attenuated when the 10 prefectures with the largest decline in pig farms were excluded (0.55, 0.32 to 0.93) (Figure 2A; Supplementary Figure S2). The number of surveyed northern prefectures fell from 8 in 2008–2020 to 4–6 in 2021–2026. The model-adjusted decline in overall seroprevalence (−0.094 logits/year) disappeared when pigs per farm was removed from the model (−0.005) and in continuously surveyed prefectures (+0.023); it is exploratory.

**Figure 2.**
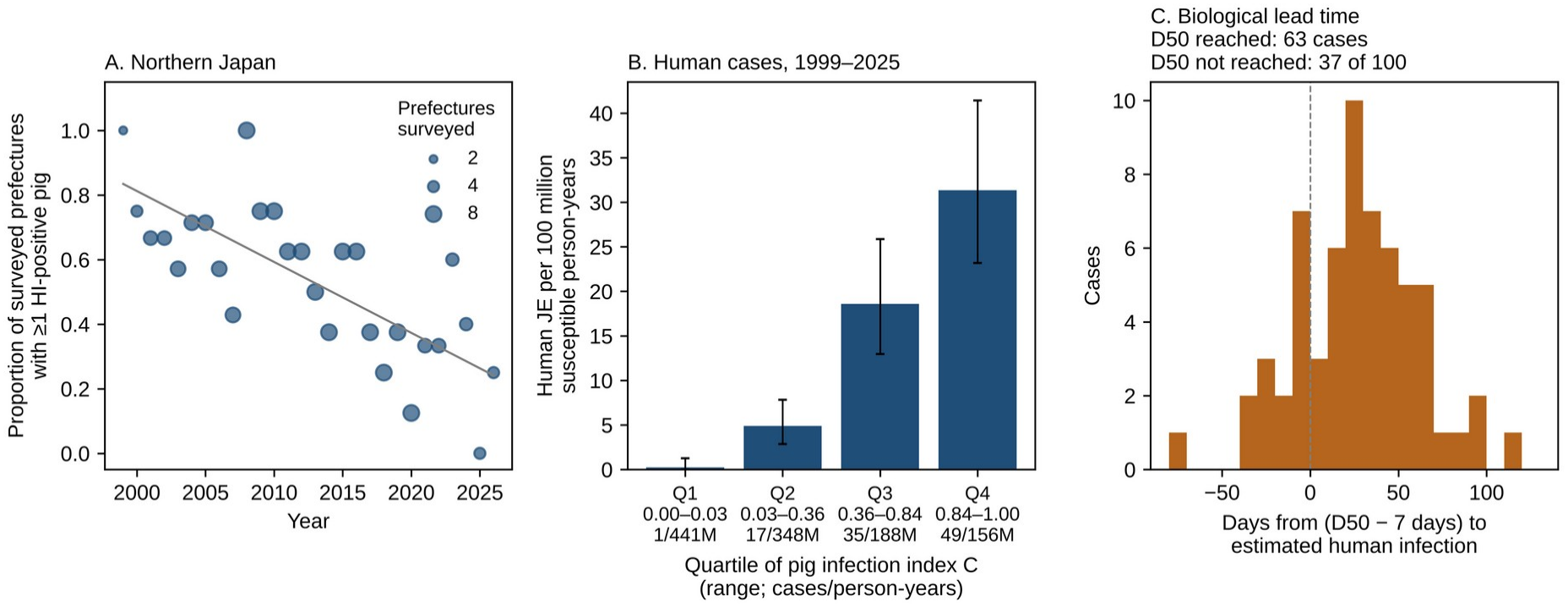
Detection of pig infection and its relationship with human Japanese encephalitis, Japan. A) Proportion of surveyed prefectures in northern Japan (Hokkaido, Tohoku, and Hokuriku) with ≥1 HI-positive pig, by year; point size indicates the number of surveyed prefectures, and the line is a weighted linear fit for display. B) Human incidence per 100 million estimated susceptible person-years by quartile of the late-September pig infection index C in surveyed prefecture-years, 1999–2025; bars show exact Poisson 95% CIs, with cases and susceptible person-years below each bar. C) Days from the prefecture’s D50 minus 7 days (seroconversion interval) to the estimated infection date for the 63 cases in prefecture-years in which D50 was reached; 37 of 100 cases occurred in prefecture-years in which D50 was not reached. HI, hemagglutination inhibition.

### Pig infection intensity and human cases

Human incidence rose across quartiles of C (Figure 2B); the rate ratio per interquartile range of C (0.81) was 8.4 (95% CrI 3.7 to 18.5). The between-prefecture rate ratio per interquartile range was 8.7 (3.7 to 20.2), whereas the within-prefecture rate ratio was 1.12 per 0.1 increase in C (0.92 to 1.35) (Table 2). Results were similar with a total-population offset, a zero-inflated model, or 2026 included (8.1, 3.6 to 17.7). Using the late-August exposure, the rate ratio per interquartile range (0.47) was 2.7 (1.5 to 4.7).

**Table 2.**
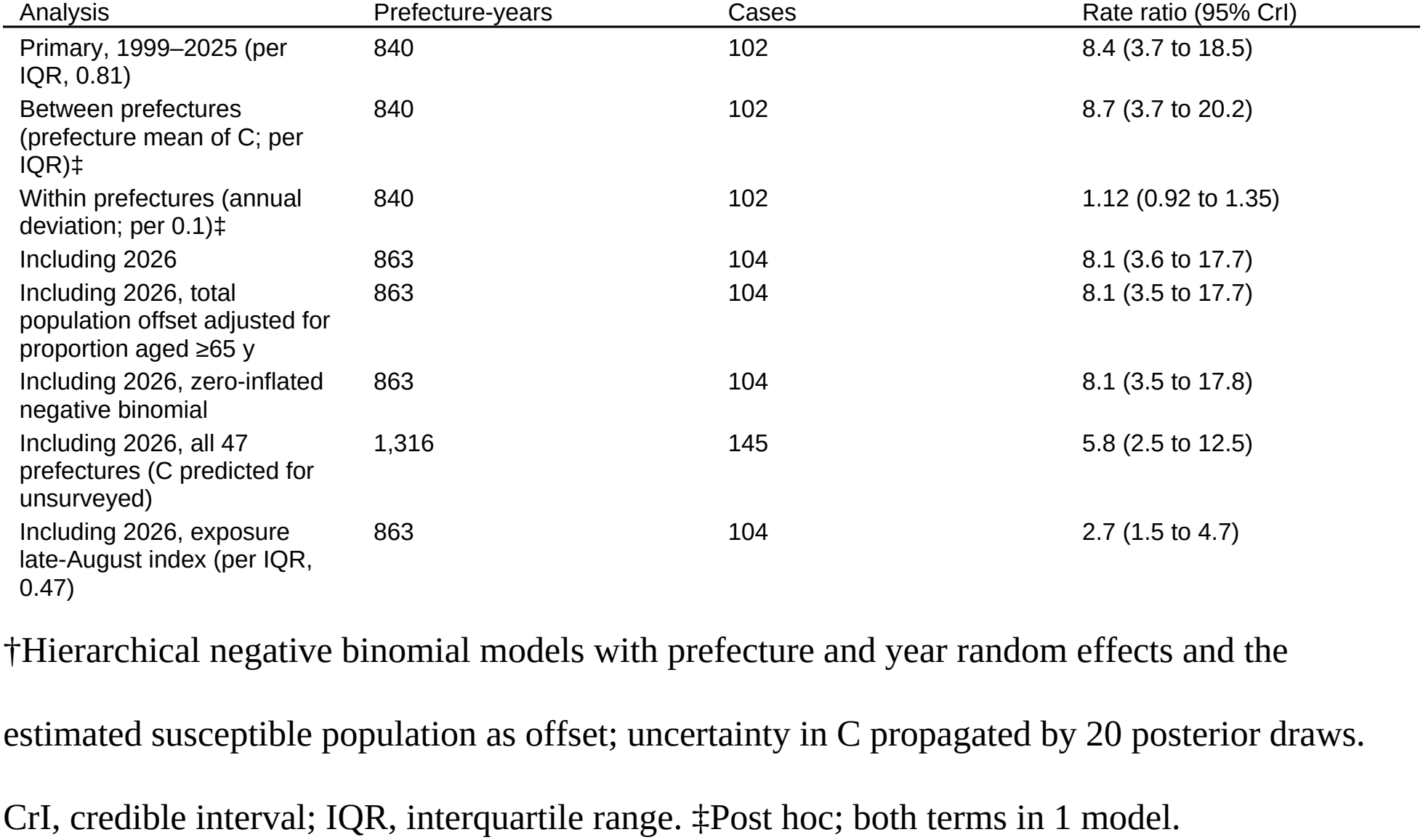
Association between late-season pig infection index C and human Japanese encephalitis, Japan†.

| Analysis | Prefecture-years | Cases | Rate ratio (95% CrI) |
|---|---|---|---|
| Primary, 1999–2025 (per IQR, 0.81) | 840 | 102 | 8.4 (3.7 to 18.5) |
| Between prefectures (prefecture mean of C; per IQR)‡ | 840 | 102 | 8.7 (3.7 to 20.2) |
| Within prefectures (annual deviation; per 0.1)‡ | 840 | 102 | 1.12 (0.92 to 1.35) |
| Including 2026 | 863 | 104 | 8.1 (3.6 to 17.7) |
| Including 2026, total population offset adjusted for proportion aged ≥65 y | 863 | 104 | 8.1 (3.5 to 17.7) |
| Including 2026, zero-inflated negative binomial | 863 | 104 | 8.1 (3.5 to 17.8) |
| Including 2026, all 47 prefectures (C predicted for unsurveyed) | 1,316 | 145 | 5.8 (2.5 to 12.5) |
| Including 2026, exposure late-August index (per IQR, 0.47) | 863 | 104 | 2.7 (1.5 to 4.7) |

†Hierarchical negative binomial models with prefecture and year random effects and the estimated susceptible population as offset; uncertainty in C propagated by 20 posterior draws. CrI, credible interval; IQR, interquartile range. ‡Post hoc; both terms in 1 model.

### Lead time and prediction

Among 100 cases with date information, the structural curve stood at a median of 0.42 (interquartile range 0.08 to 0.86) on the estimated infection date. Among the 63 cases in prefecture-years where D50 was reached, infection followed D50 minus 7 days by a median of 27 days (interquartile range 6 to 51); 37 of 100 cases occurred where D50 was not reached (Figure 2C). Available warning time from the first period with ≥50% seroprevalence to onset was a median of 12.5 days (interquartile range −12 to 43; 84 cases), and from the first period with ≥10%, 34 days (16 to 60; 97 cases); among cases with exact onset dates, it was 1.5 days (−14.5 to 23.5; 26 cases) after ≥50%.

For late-season cases (626 prefecture-years, 40 with a case), previous incidence and temperature discriminated moderately (area under the curve [AUC] 0.73; Brier score 0.057 vs 0.060 for the constant model). Adding pig indicators did not improve performance (AUC 0.68; difference −0.05, 95% CI −0.13 to −0.002) and pig indicators alone performed no better than the constant model (AUC 0.50) (Table 3); results were similar for 2006–2023 and under a 20-day reporting delay.

**Table 3.** Rolling-origin prediction of prefecture-years with ≥1 human Japanese encephalitis case with onset in September or later (by onset date or month; by report week in 2024–2025), Japan, 2006–2025†.

| Model | AUC | PR-AUC | Brier score | Calibration slope |
|---|---|---|---|---|
| Constant (training-period proportion) | 0.43 | 0.06 | 0.060 | — |
| Previous incidence + temperature | 0.73 | 0.16 | 0.057 | 1.37 |
| Previous incidence + | 0.68 | 0.14 | 0.058 | 0.98 |
| Model | AUC | PR-AUC | Brier score | Calibration slope |
| temperature + pig indicators |  |  |  |  |
| Pig indicators only | 0.50 | 0.06 | 0.061 | −0.06 |

†Retrospective rolling-origin evaluation; prediction date August 10, assuming pig samples collected through July 31 were available; 626 surveyed prefecture-years, 40 with ≥1 late-season case. Adding pig indicators: difference in AUC −0.05 (95% CI −0.13 to −0.002), PR-AUC −0.02 (−0.06 to 0.02), Brier score +0.001 (−0.0001 to 0.002), by prefecture-cluster bootstrap. AUC, area under the receiver operating characteristic curve; PR-AUC, area under the precision–recall curve. The constant model varies only between years, so its AUC (pooled over years) reflects year-to-year variation in the training proportion; —, not estimated. A calibration slope near zero or negative indicates no useful ranking.

## Discussion

Over 28 seasons and nearly 100,000 sentinel pigs, we did not detect a clear shift in the timing of JEV amplification in Japan despite warming of ≈0.5°C/decade. Advances of several days per decade cannot be excluded, and the change estimated to correspond to warming was small (≈1–2 days/decade) and, under the model’s assumptions, an advance. Short-term temperature fluctuations were associated with pig infection at the expected lags, detection of seropositive pigs declined in northern prefectures, and pig infection intensity aligned with the geography of human JE.

Our results agree with the earlier Kumamoto observation that pig seroconversion did not advance and that nonclimatic factors matter (Ogata et al., 1986). Climate is one of several drivers of JEV ecology, alongside host availability, vector habitat, and precipitation (Keiser et al., 2005; Kurane et al., 2013; Le Flohic et al., 2013). The number of pig farms fell by ≈75% in the average prefecture since 1999 (Ministry of Agriculture, Forestry and Fisheries, 2026), and since 2019 CSF vaccination and intensified farm biosecurity may have further reduced mosquito contact and altered which pigs reach slaughter; restricting the analysis to 1999–2017 did not change the conclusion. The attenuation of the northern decline after excluding prefectures with the largest loss of farms and the dependence of the adjusted overall seroprevalence trend on the pigs-per-farm covariate are compatible with a role for husbandry change, but these analyses cannot separate husbandry effects from changes in which prefectures were analyzed; we regard this mechanism as a hypothesis.

The timing analyses illustrate a general limitation of cross-sectional serosurveillance. Seroprevalence in northern and eastern Japan rarely reached 50% within the sampling window, so D50 was informative mainly in western Japan. Moreover, when plateau seroprevalence falls, the date of reaching 50% becomes later or undefined even if the seasonal curve does not move, so D50 summarizes timing and intensity jointly. An advance in phase offset by declining intensity therefore cannot be excluded, and the phase-shift model was too weakly identified to resolve this. Before registration, simulation indicated limited power (≈30%–65%) to detect −5 days/decade, consistent with the observed precision.

For public health, pig serosurveillance delineates where human risk concentrates, although estimates in the lowest quartile rest on few cases. This gradient is relevant to vaccination policy for older adults, who account for most cases in Japan (Arai et al., 2008). However, pig data available by August 10 did not improve prediction of later cases, and the warning time was short and variable; other prediction dates, indicators, or spatial scales might perform differently. Linking pig serosurveillance with mosquito infection data and human diagnostic testing, consistent with One Health surveillance, might improve early warning.

This study has limitations. First, it is ecologic; the pig–human association is mainly between prefectures and cannot be separated from regional factors such as rice cultivation and pig density. Second, sentinel pigs are sampled at 1–2 slaughterhouses per prefecture, may originate elsewhere, and were sampled within windows and prefectures that changed over time. Third, temperature was measured at prefectural capitals, precipitation was not modeled, and attribution applies short-term responses to long-term warming. Fourth, human JE is underdiagnosed, onset dates were often imprecise, and most cases were located by reporting prefecture. Fifth, the model overpredicted seroprevalence in Hokkaido–Tohoku in later years, and 2 sensitivity analyses narrowly missed the convergence criteria (R̂ 1.012 and 1.014, for variance components only). Finally, HI testing does not distinguish genotypes; genotype V detected in South Korea (Kim et al., 2015) could alter future pig–human relationships.

In conclusion, Japan’s sentinel pig record provides no clear evidence of the earlier JEV seasons expected under warming, although moderate advances cannot be excluded, and detection of infected pigs has declined in surveyed northern prefectures. Pig serosurveillance remains useful for mapping where human JE risk is concentrated, and its continuation, linked with entomologic and human surveillance, is needed to detect future changes driven by climate or new genotypes.

## Acknowledgments

The author thanks the prefectural public health institutes and the Japan Institute for Health Security (formerly the National Institute of Infectious Diseases) for conducting and publishing the National Epidemiological Surveillance of Vaccine-Preventable Diseases.

## Author Contributions

Satoshi Kutsuna: conceptualization, data curation, formal analysis, investigation, methodology, software, visualization, writing – original draft, and writing – review and editing.

## Statements and Declarations Ethical considerations

The study used only publicly available, aggregate, nonidentifiable data from routine human and animal surveillance; no animals were sampled for this study. It was therefore outside the scope of Japan’s ethical guidelines for medical research involving human subjects, and ethics approval was not required.

## Consent to participate

Not applicable.

## Consent for publication

Not applicable.

## Data availability

The source data are publicly available from the Japan Institute for Health Security, the Infectious Diseases Weekly Report, the Japan Meteorological Agency, and e-Stat (Portal Site of Official Statistics of Japan). The reconstructed analysis datasets and the analysis code are openly available in the Open Science Framework at https://osf.io/pmztv.

## Use of generative artificial intelligence

Claude Opus 5.5 (Anthropic; accessed via the Claude application, October–November 2026) was used through conversational prompts to assist with writing data-extraction code and statistical programming, to generate simulated prepublication critique, and to draft and edit language. The author reviewed and verified all code, analyses, numerical results, references, and text, and takes full responsibility for the content. Figures were generated from the analysis code; no generative image model was used. No personal or sensitive data were provided to the tool.

## Supplemental material

Supplementary Appendix: supplementary methods (data reconstruction, model specification, derivation of timing outcomes, uncertainty propagation, temperature attribution, post hoc analyses, and human-case models), Supplementary Tables S1–S9, and Supplementary Figures S1–S2.

