## Supplementary Appendix for "Timing of Japanese Encephalitis Virus Infection in Sentinel Pigs, Temperature, and Human Disease, Japan, 1999–2026"

#### Supplementary Methods

##### 1. Data reconstruction

**Pig data.** Annual reports (fiscal years 2003–2022, Table 1) list, for each prefecture, slaughterhouse location, and sampling date, the number of pigs tested, the number HI-positive (≥1:10), and, for samples with HI ≥1:40 (≥1:10 in Hokkaido and Tohoku), the number tested and positive by 2-mercaptoethanol (2-ME) treatment. The 2023 annual report table duplicates the 2019 table; 2023 was therefore taken from rapid bulletins. For 1999–2002 and 2023–2026, rapid bulletins report prefecture × sampling-date results; for 2026, the monthly summary dated October 14, 2026 (sampling through late September) was used. Sampling dates were assigned to 10-day periods (days 1–10, 11–20, and 21–end of month), represented on a standardized seasonal time scale with midpoints at (month − 1) × 30.4 + 5, 15, or 25 days; this scale differs from calendar day of year by at most 2 days and is used consistently for pig data, temperature periods, and derived outcomes. Intervals involving human dates (lead time and warning time) were computed on calendar dates: D50/D10 were converted from the seasonal scale to dates within the month in proportion to the month’s length, and the end of a sampled period was taken as day 10, 20, or the last day of the month. In 386 records from 1999–2002, bulletins reported the number tested (median 20 pigs) and the percentage positive; the count was reconstructed as round(percentage × number tested / 100). Because the denominator was reported, this reconstruction is exact except for rounding of the published percentage; a sensitivity analysis excluded the affected 343 cells (S10).

**Human data.** For 2003–2023, case-level tables in the annual reports give the reporting prefecture, onset (date for 40 cases, month only for 65), age, and, for 10 domestic cases, an estimated place of infection (Table S8). For 1999–2002 and 2024–2026, case counts by reporting prefecture were taken from Infectious Diseases Weekly Report year-end cumulative counts; individual timing was available only as the report week from the weekly tables (33 of 40 cases; the remaining 7, all in 1999–2002, have no date and were not used in timing analyses). Undated cases did not affect the prediction outcome, which was evaluated for 2006–2025. 2026 counts were available only through epidemiologic week 27.

**Susceptible population.** For each prefecture, year, and age group (0–4, 5–9, 10–14, 15–19, 20–29, …, 50–59, ≥60 years), the population (official estimates, both sexes; 2025–2026 carried forward from 2024) was multiplied by 1 minus the national age-group–specific neutralizing-antibody seroprevalence (≥1:10) from the national serosurvey. Missing serosurvey years were imputed (2005 by linear interpolation; 1999–2004 set to 2004 values; 2024–2026 to 2023 values). The serosurvey samples a limited number of prefectures each year and does not provide prefecture-specific estimates, so the offset reflects age structure and national immunity rather than local immunity; results with a total-population offset adjusted for the proportion aged ≥65 years were nearly identical.

#### 2. Pig infection model (Model A)

For prefecture $i$, year $y$, and 10-day period with midpoint day $t$, with $n$ pigs tested and $Y$ HI-positive,

$Y\mathrm{iyt} \sim \mathrm{Binomial}(n\mathrm{iyt}, p\mathrm{iyt})$, $\mathrm{logit}\ p\mathrm{iyt} = a + \mathbf{B}(t)^{\mathrm{T}}\mathbf{s}\mathrm{r(i)} + \beta(y - 2012) + \mathbf{x}\mathrm{iy}^{\mathrm{T}}\boldsymbol{\theta} + u\mathrm{i} + v\mathrm{y} + e\mathrm{iyt} + w\mathrm{iyt}.$

$\mathbf{B}(t)$ is a natural cubic spline basis with knots at days 100, 150, 190, 230, 270, and 310, with region-specific coefficients $\mathbf{s}\mathrm{r}$ for 4 regions (Hokkaido–Tohoku; Kanto–Hokuriku–Chubu; Kinki–Chugoku–Shikoku; Kyushu–Okinawa). Covariates $\mathbf{x}$ were latitude, log total pigs, log pigs per farm, and log paddy-rice area (each standardized), CSF farm outbreak (0/1), and indicators for the rapid-bulletin periods (1999–2002 and 2023–2026). Pig numbers are not published by the Livestock Statistics Survey in agricultural census years; values for 2005, 2010, 2015, and 2020 were log-linearly interpolated from adjacent years, and values for 2025–2026 (pigs and paddy-rice area) were carried forward from 2024, as prespecified. $u_i$ follows the BYM2 model with a scaled intrinsic conditional autoregressive component (adjacency by shared borders; Hokkaido–Aomori and Okinawa–Kagoshima linked). $v_y \sim N(0, \sigma_v^2)$. $e_{iyt}$ is a first-order autoregressive process over the ordered sampled periods within each prefecture-year (innovation form), and $w_{iyt} \sim N(0, \sigma_w^2)$. Priors: $a \sim N(0, 2^2)$; $\mathbf{s} \sim N(0, 1)$; $\beta \sim N(0, 0.1^2)$; $\boldsymbol{\theta} \sim N(0, 1)$; $\sigma_v \sim$ half-N(0.5); $\sigma_u \sim$ half-N(1); BYM2 mixing $\varphi \sim \text{Beta}(2, 2)$; AR1 correlation $\rho = 2\rho^* - 1$ with $\rho^* \sim \text{Beta}(2, 2)$; $\sigma_e$, $\sigma_w \sim$ half-N(0.5). Sampling used the No-U-Turn sampler (numpyro backend), 1 chain per process with fixed seeds, 4 chains. If convergence criteria were not met, target acceptance and iterations were increased (2,000 + 2,000 at 0.95, then 4,000 + 4,000 at 0.98).

**Structural curve.** $p^*_{iy}(t) = \text{expit}\{a + \mathbf{B}(t)^T \mathbf{s}_{r(i)} + \beta(y - 2012) + \mathbf{x}_{iy}^T \boldsymbol{\theta} + u_i + v_y\}$, evaluated on a daily grid (days 60–339) for each posterior draw.

**Derived outcomes.** $D_q$ ($q = 0.5, 0.1$) is the first grid day with $p^* \geq q$ (first passage; curves need not be monotone). With first and last sampled midpoint days $t_f$ and $t_l$: if $D_q < t_f$, $D_q$ is left-censored at $t_f$; if $t_f \leq D_q \leq t_l$, it is observed; if $D_q > t_l$ or the curve never reaches $q$ on the grid, it is right-censored at $t_l$. The primary analysis therefore treats “not reached within the window” and “never reached” alike; the 2-part analysis (Section 4) separates them. C is $p^*(268)$.

**Trend estimation and uncertainty.** For each draw $m = 1, …, M$ ($M = 1,000$), a normal interval-censored (Tobit) regression $D_{iy} = \alpha + \tau(y - 2012)$ + prefecture fixed effects + $\varepsilon$ was fitted by penalized maximum likelihood, with year-clustered sandwich variance $V_m$ for the slope $\hat{\tau}_m$. Prefecture fixed effects carry a weak ridge penalty ($10^{-3} \cdot \Sigma\alpha_i^2$) and $\sigma$ is bounded (3–200 days), so that the likelihood has a finite optimum when all observations of a prefecture are right- (or left-) censored; in that case the prefecture intercept moves far beyond the window, the prefecture’s likelihood contribution becomes nearly flat in τ, and its contribution to the trend is expected to be limited. Because the penalty applies to the dummy coefficients relative to the reference prefecture, we checked the warming estimate with a 100-fold weaker penalty and with a different reference prefecture (Table S2D). About half of the prefectures (median 20 of 40 across draws) were in this situation for D50; excluding them gave similar estimates (Table S5). Draw-specific results were pooled as the normal mixture $F(x) = M^{-1}\Sigma_m \Phi\{(x - \hat{\tau}_m)/\sqrt{V_m}\}$, whose variance is the mean within-draw variance plus the ($1/M$-weighted) between-draw variance; this propagates both second-stage estimation uncertainty and posterior uncertainty in the derived outcomes and is close to, but not identical with, the finite-$M$ total variance of Rubin’s rules. For most estimands, quantiles were obtained by drawing one value $\tau^*_m \sim N(\hat{\tau}_m, V_m)$ per draw; for the warming estimates, whose upper limits lie near zero, quantiles were computed directly from $F$ by root finding, with Monte Carlo standard errors from resampling draws. Because the second stage is frequentist, we call the resulting 2.5th–97.5th percentiles a 95% uncertainty interval rather than a credible interval. Intervals reflecting between-draw variation alone were about half as wide. The combined distribution is a device for propagating both sources of uncertainty, not a posterior distribution, and we do not interpret its tail areas as probabilities of the true trend.

#### 3. Temperature model (Model B) and attribution

Daily mean temperatures at each prefectural capital (missing days filled by the mean of the 3 days on either side) were averaged by 10-day period, giving $T_{iyj}$ for prefecture $i$, year $y$, and period index $j$ (1–36). The deviation $\Delta T_{iyj} = T_{iyj} - \text{mean}_{1999–2026}(T_{i \cdot j})$ was decomposed, separately for each prefecture and period, into a linear year trend $\Delta T^{trend}_{iyj}$ (ordinary least squares on year) and a residual $\Delta T^{anom}_{iyj}$. Model B added to Model A the term $\Sigma_{\ell=0}^{5} f(\ell)\Delta T^{anom}_{i,y,j-\ell}$, with $f(\ell) = \mathbf{b}(\ell)^T\boldsymbol{\gamma}$, $\mathbf{b}(\ell) = [1, (\ell - 2.5)/2.5, ((\ell - 2.5)/2.5)^2]$, $\boldsymbol{\gamma} \sim N(0, 1)$, keeping the linear year term β; the temperature coefficients are thus identified from short-term fluctuations around each prefecture’s trend. The cumulative effect of a sustained 1°C change is $\Sigma_\ell f(\ell)$.

The counterfactual warming component was $\Delta T^{cf}_{iyj} = \text{mean}_{1999–2003}(\Delta T^{trend}_{i \cdot j})$. For each posterior draw, the counterfactual linear predictor equals the observed structural predictor plus $\Sigma_\ell f(\ell)(\Delta T^{cf} - \Delta T^{trend})_{i,y,j-\ell}$, with all other terms ($\beta$, $v_y$, covariates, $u_i$) held at their draw values. D50 and its Tobit trend were computed under observed ($\tau_{obs}$) and counterfactual ($\tau_{cf}$) predictors within the same draw. Because both are estimated from the same prefecture-years, the within-draw variance of the difference is $V_{obs} + V_{cf} - 2\text{Cov}(\hat{\tau}_{obs}, \hat{\tau}_{cf})$. We computed it from the year-cluster influence contributions $\psi_g = [\mathbf{H}^{-1}\mathbf{G}_g]_\tau$ of each fit ($\mathbf{H}$, Hessian; $\mathbf{G}_g$, summed score of year $g$) as $\{n_g/(n_g - 1)\}\Sigma_g(\psi_{g,obs} - \psi_{g,cf})^2$, and combined $\tau_{obs} - \tau_{cf}$ across draws as above. Convergence of every fit (optimizer success flag, $\sigma$ at a bound, Hessian condition number) was recorded (Table S2D). The first version of this analysis used $V_{obs} + V_{cf}$, which ignores the strong positive correlation of the 2 estimates and overstated the uncertainty (Table S2D gives both). Applying $\boldsymbol{\gamma}$ to the trend component assumes that responses to short-term fluctuations apply to gradual warming. Model B′ removes $\beta$ and enters the undecomposed $\Delta T$, so that temperature can absorb the trend. Growing degree-days were accumulated from March 1 (or January 1) above 10°C, 12°C, or 15°C, with daily means capped at 35°C, and decomposed in the same way.

#### 4. Post hoc analyses in response to prepublication review

**Two-part analysis.** For each of 400 posterior draws, $R_{iy} = 1$ if $p^*_{iy}(t) \geq 0.5$ at any grid day. The trend in $R$ was estimated by a linear probability model with prefecture fixed effects and year-clustered variance; the trend in D50 was estimated, as in the primary analysis, among prefecture-years with $R = 1$ (left- or right-censored by the window where applicable). Both were pooled across draws using a normal mixture, as above. Because conditioning on $R = 1$ can induce selection, this analysis is descriptive.

**Regional analysis.** The primary D50 Tobit trend was estimated separately for Kinki–Chugoku–Shikoku, Kyushu–Okinawa, and the 2 combined (western Japan), where D50 was observed within the window in 40%–66% of prefecture-years.

**Phase-shift model (exploratory).** logit $p_{iyt} = \mathbf{B}(t - \delta(y - 2012))^{T}\mathbf{s}_{r(i)} + \kappa_i + \lambda_y$, with prefecture ($\kappa$) and year ($\lambda$) fixed effects absorbing changes in level, fitted by binomial maximum likelihood with $\delta$ searched over ±2 days/year. In the real data, the dispersion-scaled profile interval and the year-block bootstrap interval (100 resamples of whole years) differed greatly, and the bootstrap reached the search boundary; in simulation the estimator was biased toward earlier timing under no change and under intensity decline (25 replicates). We therefore regard $\delta$ as weakly identified and do not use it for inference.

**Simulation (exploratory).** Using the actual survey design (prefectures, years, periods, and pigs tested), data were generated from $p_{iy}(t) = c_{iy}\ \text{expit}\{(t - m_{iy})/12\}$, with prefecture-specific midpoint $m$ and plateau $c$ calibrated to the observed data, year (SD 8 days) and prefecture-year (SD 15 days) noise in $m$, and log-normal noise (SD 0.3) in $c$, truncated to [0.01, 0.98] so that probabilities remain in (0, 1). Scenarios: no change; advance of $m$ by 5 days/decade (horizontal shift); intensity decline only ($c \times \exp[-0.04(y - 2012)]$, ≈33% per decade, $m$ unchanged); and both. Because the true D50 of this curve is $m + 12 \log\{0.5/(c - 0.5)\}$ for $c > 0.5$ and undefined for $c \leq 0.5$, a decline in $c$ delays the true D50 even when $m$ is unchanged. For each replicate we therefore defined a reference trend by applying the same censoring by the observation window and the same Tobit regression to the latent (true) D50 values of that replicate, and compared the estimated D50 trend with this reference and with the horizontal shift. The reference is replicate-specific rather than a fixed population parameter, so the proportion of intervals containing it is not a coverage probability in the usual sense. The estimate was obtained with a penalized-likelihood approximation of Model A (same spline, year, and prefecture terms; no MCMC), so the simulation assesses the derivation and second-stage regression, not the coverage of the full Bayesian procedure. 200 replicates per scenario were run; Monte Carlo standard errors are reported.

**Within- and between-prefecture decomposition.** In the human-case model, $\gamma \cdot C_{iy}$ was replaced by $\gamma_B \cdot \bar{C}_i + \gamma_W \cdot (C_{iy} - \bar{C}_i)$, where $\bar{C}_i$ is the prefecture mean over surveyed years, recomputed within each of the 20 posterior draws of C.

**Prediction.** See main text. Logistic regression models were refitted for each origin year using only earlier years; previous incidence was the mean annual case count in the prefecture in all earlier years ($\log 1 + x$). Prefectures were resampled with replacement (2,000 resamples) to obtain intervals for differences in AUC, PR-AUC, and Brier score. The 10-day (prediction) and 7-day (warning time) reporting delays are assumptions, not measured values; prediction was repeated with a 20-day delay (samples through July 20) and with evaluation restricted to 2006–2023, when outcomes were classified from onset month or date rather than report week (Table S9).

**Posterior predictive check.** For 300 posterior draws, the AR1 term and observation-level effect were regenerated from the draw’s $\rho$, $\sigma_e$, and $\sigma_w$ and added to the linear predictor, and replicate counts were drawn from the binomial likelihood for every observed cell. We compared observed and replicated pooled seroprevalence by region and period, the proportion of cells with no positive pig, and the proportion of prefecture-years in which any sampled period reached 50% (Table S7). Figure S1 compares observed seroprevalence with the structural curve (excluding AR1 and observation-level terms), which is the quantity from which timing outcomes are derived; because of the nonlinearity of the logit link, the structural curve is not expected to equal the mean of the observations.

#### 5. Human-case model

$\log \mu_{iy} = \log S_{iy} + \alpha + \gamma \cdot z_{iy} + u_i + v_y$, $Y_{iy} \sim \mathrm{NegBin}(\mu_{iy}, \varphi)$, with $z = (\mathrm{C} - \mathrm{median})/\mathrm{IQR}$, $\alpha \sim \mathrm{N}(\log[\Sigma \mathrm{Y}/\Sigma \mathrm{S}], 2^2)$, $\gamma \sim \mathrm{N}(0, 1)$, $u_i \sim \mathrm{N}(0, \sigma_u^2)$, $v_y \sim \mathrm{N}(0, \sigma_v^2)$, $\sigma_u$, $\sigma_v \sim \text{half-N}(1)$, and $1/\sqrt{\varphi} \sim \text{half-N}(1)$. For each of 20 draws of C (Model A posterior), 4 chains × 1,000 + 1,000 iterations were run (all met convergence criteria); 4,000 samples of $\gamma$ were taken from each and pooled. The between-draw variance of $\gamma$ was 9% of the total (0.014 vs within-draw 0.153). Monte Carlo standard errors of the pooled rate ratio, obtained by resampling the 20 draws, were 0.22 for the median (8.4) and 0.14 and 0.41 for the 2.5th and 97.5th percentiles.

### Supplementary Tables

**Table S1.** Deviations from and clarifications of the registered protocol (version 1.0, OSF https://osf.io/zh2w7, registered October 21, 2026; Aim 2 power addendum October 22, 2026)*

| Item | Deviation or clarification | Timing | Reason |
|---|---|---|---|
| Human seroprevalence | Neutralizing antibody (≥1:10) rather than HI seroprevalence used for the susceptible population | Before Aim 2 fit | National serosurvey reports neutralizing antibodies only |
| Missing serosurvey years | 2003 set to 2004 values; 2005 interpolated; 1999–2002 = 2004; 2024–2026 = 2023 | Before Aim 2 fit | Tables absent from annual reports; protocol imputation rules |
| Human case source | 2003–2023 cases from annual report Table 3 (onset year; estimated place of infection when recorded [10 of 105 domestic cases], otherwise reporting prefecture); other years Infectious Diseases Weekly Report year-end cumulative counts by reporting prefecture | Before Aim 2 fit | Weekly report sums undercount finalized cases |
| Stored posterior variables | Only variables needed for derivation stored | Before fit | Memory limits; estimands unaffected |
| HI ≥1:40 (S4) | Reconstructed from 2-ME-tested counts; Hokkaido/Tohoku excluded; prefecture-years with any untested positive sampling excluded (274 prefecture-years remain) | Before S4 fit | 2-ME not performed for ≈30% of positive samplings |
| Continuously surveyed prefectures (S11) | All 28 seasons (9 prefectures) | Before S11 fit | Literal protocol definition |
| GDD without upper limit (T7) | Not fitted | Before fit | Identical to GDD with 35°C cap (no daily mean >35°C) |
| Station substitution | Not performed | Before fit | Station data for pig-producing areas not obtainable |
| MCMC settings for later sensitivity analyses | Started at 4 chains × 4,000 + 4,000 iterations (target acceptance 0.98) | Before fit | Computational time; convergence criteria unchanged |
| Aim 2 excluding 2026 | Additional analysis excluding 2026 | Post hoc (Oct 26) | Human data available only through week 27 |
| Identifiability simulation, AR term | Season-level noise added to the identifiability simulation; D50 recomputed including the AR term (S18) | Post hoc (Oct 26) | Interpretation of precision |
| Primary period for human-case analyses | 1999–2025 made primary; analyses including 2026 reported as sensitivity analyses (H1–H6) | Post hoc, prepublication review (Oct 27) | Incomplete 2026 human season |
| Interval terminology | Intervals from per-draw regressions pooled using a normal mixture termed 95% uncertainty intervals (UI) | Prepublication review | Combined distribution is not a posterior distribution |
| C*t* | Evaluation date fixed at the 10-day period preceding the national median estimated infection date pooled over all cases and years (day 238), applied to all prefecture-years | Post hoc, prepublication review | Avoid exposure definitions dependent on same-year cases |
| Within/between decomposition (P1) | Prefecture mean and annual deviation of C as separate terms | Post hoc, prepublication review | Separate geographic from temporal contrasts |

| Item | Deviation or clarification | Timing | Reason |
| --- | --- | --- | --- |
| Two-part, regional, and phase-shift analyses (P2–P4) | See Supplementary Methods, section 4 | Post hoc, prepublication review | Right-censoring and vertical-shift structure of Model A |
| Shift-versus-intensity simulation (P5) | See Supplementary Methods, section 4 and Table S4 | Post hoc, prepublication review | Bias and coverage of the D50 pipeline |
| Prediction (P6) | Prediction date August 10, pig samples through July 31, outcome onset ≥September 1, constant/previous incidence + temperature/+ pig models, prefecture-cluster bootstrap; replaces the original annual-occurrence analysis | Post hoc, prepublication review | Align prediction time and outcome |
| Attribution variance | Within-draw variance of the observed–counterfactual difference computed with covariance (joint year-cluster influence functions) instead of V_obs + V_cf | Post hoc, second prepublication review (Oct 27) | Correlated estimates from the same data |
| Simulation target (P5) | Re-run with 200 replicates; D50 evaluated against the true D50 trend of the generating curves; phase-shift model not re-evaluated | Post hoc, second review | D50 depends on intensity |
| Phase-shift model (P4) | Reclassified as exploratory; removed from main tables | Second review | Weak identification |
| Posterior predictive check | Replicated-data check added (Table S7) | Second review | Structural curve is not the observation mean |
| Prediction sensitivity | 20-day reporting delay; evaluation restricted to 2006–2023 | Second review | Assumed delays; report-week outcomes in 2024–2025 |
| Interval quantiles for warming estimates | Computed from the normal-mixture distribution (root finding) with 2,000 draws (primary) and Monte Carlo SEs; fit diagnostics recorded; penalty and reference-prefecture checks | Post hoc, third prepublication review (Oct 28) | Upper limits near zero |
| Calendar dates for lead and warning times | Seasonal-scale D50/D10 and sampling periods converted to calendar dates | Post hoc, third review | Consistency with human onset dates |
| Warning time (P7) | Available warning time from observed surveillance results reported separately from biological lead time; exact-onset-date subset | Post hoc, prepublication review | Separate biological and operational intervals |

*Implementation clarifications were recorded in a dated deviation log before the affected model was fitted; analyses added after results were seen are labeled post hoc. Before registration, data had been extracted and checked for completeness and the identifiability simulation had been run; no outcome model had been fitted. 2-ME, 2-mercaptoethanol; AR, autoregressive; GDD, growing degree-days; HI, hemagglutination inhibition.

**Table S2A.** Model A sensitivity analyses: timing and intensity (95% UI)*

| ID | Analysis | D50, days/decade | D10, days/decade | C, logits/decade | $\hat{R}$ max / ESS min |
|---|---|---|---|---|---|
| — | Primary analysis | −1.6 (−8.5 to 5.7) | −0.3 (−7.2 to 6.8) | 0.02 (−0.40 to 0.44) | 1.008 / 447 |
| S1 | Common observation window (Jul–Sep) | −0.8 (−6.4 to 5.1) | 0.6 (−5.1 to 6.0) | −0.02 (−0.42 to 0.40) | 1.005 / 471 |
| S2 | 2003–2022 only (annual reports) | −2.1 (−11.6 to 7.5) | −0.5 (−10.2 to 9.7) | 0.01 (−0.61 to 0.62) | 1.003 / 886 |
| S3 | Excluding 2020–2022 | −0.7 (−7.9 to 7.2) | 0.3 (−6.9 to 7.0) | −0.03 (−0.47 to 0.41) | 1.005 / 875 |
| S4 | HI ≥1:40† | 1.8 (−7.5 to 11.2) | 2.2 (−7.7 to 12.4) | −0.20 (−1.04 to 0.66) | 1.012 / 522 |
| S5 | Excluding CSF outbreak prefecture-years | −1.7 (−8.5 to 5.2) | −0.4 (−7.2 to 6.2) | 0.03 (−0.39 to 0.44) | 1.004 / 1215 |
| S6 | 1999–2017 (before CSF reemergence)† | 4.0 (−4.3 to 12.5) | 4.5 (−3.7 to 13.6) | −0.24 (−0.84 to 0.36) | 1.014 / 524 |
| S7 | Wild boar CSF PCR positivity as covariate | −1.6 (−8.9 to 5.3) | −0.3 (−6.9 to 6.2) | 0.01 (−0.37 to 0.43) | 1.003 / 1166 |
| S8 | Pigs per farm removed | −0.8 (−8.2 to 5.9) | −0.1 (−7.2 to 6.5) | −0.01 (−0.42 to 0.41) | 1.005 / 1004 |
| S9 | Excluding 10 prefectures with largest farm decline | 1.1 (−5.6 to 7.8) | 2.2 (−4.2 to 8.9) | −0.14 (−0.57 to 0.30) | 1.003 / 1320 |
| S10 | Excluding back-calculated counts | −1.3 (−10.0 to 6.8) | 0.5 (−7.1 to 8.9) | −0.05 (−0.50 to 0.40) | 1.006 / 711 |
| S11 | Continuously surveyed prefectures (n = 9) | 0.1 (−8.7 to 8.6) | 1.1 (−7.0 to 9.1) | −0.15 (−0.70 to 0.43) | 1.004 / 709 |
| S12 | Hokkaido and Okinawa as islands | −1.7 (−8.6 to 5.5) | −0.1 (−6.5 to 6.2) | 0.01 (−0.41 to 0.43) | 1.003 / 1110 |
| S13 | Independent prefecture effects | −1.5 (−9.5 to 5.2) | −0.2 (−7.2 to 6.1) | 0.01 (−0.38 to 0.44) | 1.009 / 938 |

*UI, uncertainty interval (posterior draws pooled using a normal mixture); CI, confidence interval; CrI, credible interval; CSF, classical swine fever; ESS, bulk effective sample size; HI, hemagglutination inhibition. Negative timing values indicate earlier seasons. †Did not meet $\hat{R} < 1.01$ after the maximum number of attempts; failing parameters were the observation-level SD and the autoregressive correlation only ($\hat{R}$ 1.012 and 1.014).

**Table S2B.** Model A sensitivity analyses: northern detection and adjusted year trend*

| ID | Analysis | Northern detection, log-odds/decade (95% CI); prefectures | Year term $\beta$, logits/year (95% CrI) |
|---|---|---|---|
| — | Primary analysis | −1.09 (−1.58 to −0.61); 9 | −0.094 (−0.162 to −0.022) |
| S1 | Common observation window (Jul–Sep) | −1.04 (−1.54 to −0.53); 9 | −0.095 (−0.162 to −0.019) |
| S2 | 2003–2022 only (annual reports) | −1.36 (−2.08 to −0.63); 9 | −0.095 (−0.175 to −0.017) |
| S3 | Excluding 2020–2022 | −1.07 (−1.62 to −0.52); 9 | −0.089 (−0.161 to −0.010) |
| S4 | HI ≥1:40† | −2.56 (−5.23 to 0.10); 3 | −0.066 (−0.170 to 0.038) |

| ID | Analysis | Northern detection, log-odds/decade (95% CI); prefectures | Year term β, logits/year (95% CrI) |
|---|---|---|---|
| S5 | Excluding CSF outbreak prefecture-years | −1.14 (−1.66 to −0.62); 9 | −0.088 (−0.155 to −0.019) |
| S6 | 1999–2017 (before CSF reemergence)† | −0.74 (−1.31 to −0.17); 9 | −0.066 (−0.153 to 0.019) |
| S7 | Wild boar CSF PCR positivity as covariate | −1.09 (−1.58 to −0.61); 9 | −0.091 (−0.160 to −0.020) |
| S8 | Pigs per farm removed | −1.09 (−1.58 to −0.61); 9 | −0.005 (−0.059 to 0.049) |
| S9 | Excluding 10 prefectures with largest farm decline | −0.60 (−1.13 to −0.07); 5 | −0.088 (−0.163 to −0.015) |
| S10 | Excluding back-calculated counts | −0.98 (−1.48 to −0.48); 9 | −0.091 (−0.164 to −0.022) |
| S11 | Continuously surveyed prefectures (n = 9) | −2.83 (−5.33 to −0.33); 1 | 0.023 (−0.073 to 0.117) |
| S12 | Hokkaido and Okinawa as islands | −1.09 (−1.58 to −0.61); 9 | −0.091 (−0.158 to −0.023) |
| S13 | Independent prefecture effects | −1.09 (−1.58 to −0.61); 9 | −0.096 (−0.166 to −0.025) |

*Northern detection: prefecture fixed-effects logistic regression for ≥1 HI-positive pig in surveyed prefectures of Hokkaido, Tohoku, and Hokuriku, year-clustered CI. β: model-adjusted linear year term in Model A.

**Table S2C.** Derived-outcome sensitivity analyses and first-detection model

| ID | Analysis | Estimate (95% UI) |
|---|---|---|
| S14 | D25 trend, days/decade | −1.0 (−8.1 to 6.4) |
| S15 | D50, lognormal AFT, days/decade at median | −1.6 (−9.9 to 5.7) |
| S16 | D50, Weibull AFT, days/decade at median | −1.6 (−9.0 to 6.4) |
| S17 | C as within-window maximum, logits/decade | −0.04 (−0.47 to 0.36) |
| S18 | D50 including autoregressive term (post hoc), days/decade | −2.4 (−8.5 to 4.0) |
| Y1 | First detection, ≥1 positive pig, days/decade | 17.8 (0.0 to 50.9) |
| S19 | First detection, ≥2 positive pigs, days/decade | 26.2 (−3.3 to 85.0) |
| S20 | First detection, ≥20% positive, days/decade | 40.9 (0.0 to 96.6) |
| S21 | First detection, excluding left-censored prefecture-years, days/decade | 11.9 (−7.4 to 34.7) |

AFT, accelerated failure time; UI, uncertainty interval.

**Table S2D.** Temperature models (Model B family)*

| ID | Model | D50 trend (observed), days/decade | Change in D50 corresponding to warming† | Change in D10 corresponding to warming† | Change in D50, variances added without covariance‡ | Cumulative effect, logits (95% CrI)§ | $\hat{R}$ max / ESS min |
|---|---|---|---|---|---|---|---|
| — | Mean temperature (primary Model B) | −1.6 (−8.9 to 5.3) | −1.44 (−3.14 to −0.03) | −1.48 (−3.22 to −0.02) | −1.3 (−9.5 to 6.3) | 0.20 (0.02 to 0.40) | 1.007 / 678 |

| ID | Model | D50 trend (observed), days/decade | Change in D50 corresponding to warming† | Change in D10 corresponding to warming† | Change in D50, variances added without covariance‡ | Cumulative effect, logits (95% CrI)§ | $\hat{R}$ max / ESS min |
| --- | --- | --- | --- | --- | --- | --- | --- |
| T1 | Model B′ (no linear year term, undecomposed deviation) | −3.0 (−10.2 to 3.8) | −0.69 (−2.12 to 0.76) | −0.73 (−2.26 to 0.78) | −0.7 (−9.0 to 7.7) | 0.10 (−0.09 to 0.29) | 1.005 / 922 |
| T2 | Minimum temperature | −1.5 (−8.6 to 5.6) | −2.11 (−4.28 to −0.40) | −2.08 (−4.25 to −0.35) | −2.2 (−9.6 to 5.9) | 0.28 (0.07 to 0.48) | 1.004 / 985 |
| T3 | GDD 10°C (35°C cap, from Mar 1) | −1.7 (−8.6 to 5.3) | −1.68 (−5.85 to 1.85) | −1.75 (−5.91 to 1.76) | −1.8 (−10.3 to 7.5) | 0.08 (−0.28 to 0.46) | 1.006 / 783 |
| T4 | GDD 12°C | −1.7 (−8.4 to 5.3) | −1.59 (−5.64 to 1.79) | −1.66 (−5.62 to 1.83) | −1.6 (−9.9 to 7.7) | 0.07 (−0.30 to 0.47) | 1.006 / 846 |
| T5 | GDD 15°C | −1.6 (−8.8 to 5.0) | −1.55 (−4.87 to 1.42) | −1.58 (−4.74 to 1.43) | −1.5 (−9.7 to 7.4) | 0.08 (−0.33 to 0.50) | 1.003 / 934 |
| T6 | GDD 10°C from Jan 1 | −1.7 (−9.0 to 5.3) | −1.87 (−5.61 to 1.62) | −1.90 (−5.75 to 1.39) | −1.8 (−9.9 to 6.8) | 0.09 (−0.26 to 0.44) | 1.003 / 976 |
| — | Primary, default penalty and reference (same 300 draws as below) | — | −1.27 (−3.23 to 0.14) | −1.37 (−3.41 to 0.14) | — | — | — |
| — | Primary, ridge penalty 100-fold weaker (300 draws) | — | −1.37 (−3.54 to 0.14) | −1.48 (−3.71 to 0.15) | — | — | — |
| — | Primary, different reference prefecture (300 draws) | — | −1.23 (−3.13 to 0.13) | −1.33 (−3.33 to 0.14) | — | — | — |
| T7 | GDD without upper limit | Not fitted (identical to T3) | | | | | |

*Timing columns, 95% UI. Observed trends and the comparison column use 1,000 posterior draws; covariance-corrected changes use 2,000 draws (primary) or 400 draws (T1–T6). Second-stage fits for the primary analysis and T1–T6 (excluding the 300-draw penalty and reference checks): 17,600 interval-censored regressions, 0 optimizer failures, 0 with σ at a bound, maximum Hessian condition number 3.1e+05. GDD, growing degree-days. †Within-draw variance of the observed–counterfactual difference from joint year-cluster influence functions (covariance included); quantiles from the normal-mixture distribution. Primary: Monte Carlo SE of the D50 limits 0.04 (lower) and 0.02 (upper); of the D10 limits 0.05 and 0.03; mixture probability of a positive change (delay) 0.020 (D50) and 0.023 (D10). ‡As in an earlier version (V_obs + V_cf), shown for comparison; overstates uncertainty. §Per sustained 1°C (temperature) or per 100 degree-days (GDD).

**Table S2E.** Human-case model: primary, post hoc, and sensitivity analyses (rate ratio per IQR of C, 95% CrI)

| ID | Analysis | Prefecture-years | Cases | Rate ratio |
|---|---|---|---|---|
| — | Primary, 1999–2025 | 840 | 102 | 8.4 (3.7 to 18.5) |
| P1 | Between prefectures (prefecture mean of C), 1999–2025 | 840 | 102 | 8.7 (3.7 to 20.2) |
| P1 | Within prefectures (annual deviation), per IQR / per 0.1 | 840 | 102 | 2.5 (0.5 to 11.2) / 1.12 (0.92 to 1.35) |
| H1 | Including 2026 (registered primary) | 863 | 104 | 8.1 (3.6 to 17.7) |
| H2 | H1 with total population offset, adjusted for proportion aged ≥65 y | 863 | 104 | 8.1 (3.5 to 17.7) |
| H3 | H1 with zero-inflated negative binomial | 863 | 104 | 8.1 (3.5 to 17.8) |
| H4 | H1 excluding annual-report cases without recorded place of infection‡ | 863 | 40 | 6.5 (2.8 to 14.9) |
| H5 | H1 with all 47 prefectures (C predicted for unsurveyed) | 1,316 | 145 | 5.8 (2.5 to 12.5) |
| H6 | H1 with exposure C*t* (IQR 0.47) | 863 | 104 | 2.7 (1.5 to 4.7) |

IQR of C = 0.81 (posterior medians, surveyed prefecture-years). All models met convergence criteria for all 20 draws of C. ‡The 40 retained cases comprise 9 cases with a recorded place of infection in surveyed prefecture-years and 31 from years without case-level reports (1999–2002, 2024–2026), which were located by reporting prefecture; H4 therefore does not test robustness to misclassification of place of infection. MCSE of the primary rate ratio (resampling the 20 draws of C): median 0.22, 2.5th percentile 0.14, 97.5th percentile 0.41.

**Table S3.** Censoring of D50 and D10 by region and period (classification of each prefecture-year by its most frequent category across posterior draws)*

| Region | Period | Prefecture-years | D50 left / observed / right, % | D10 left / observed / right, % |
|---|---|---|---|---|
| Hokkaido–Tohoku | 1999–2008 | 36 | 0 / 0 / 100 | 0 / 0 / 100 |
| Hokkaido–Tohoku | 2009–2017 | 45 | 0 / 0 / 100 | 0 / 0 / 100 |
| Hokkaido–Tohoku | 2018–2026 | 33 | 0 / 0 / 100 | 0 / 0 / 100 |
| Kanto–Hokuriku–Chubu | 1999–2008 | 101 | 0 / 7 / 93 | 1 / 45 / 54 |
| Kanto–Hokuriku–Chubu | 2009–2017 | 107 | 0 / 2 / 98 | 0 / 30 / 70 |
| Kanto–Hokuriku–Chubu | 2018–2026 | 76 | 0 / 5 / 95 | 1 / 25 / 74 |
| Kinki–Chugoku–Shikoku | 1999–2008 | 99 | 16 / 40 / 43 | 36 / 59 / 5 |
| Kinki–Chugoku–Shikoku | 2009–2017 | 90 | 10 / 44 / 46 | 39 / 49 / 12 |
| Kinki–Chugoku–Shikoku | 2018–2026 | 73 | 8 / 56 / 36 | 36 / 53 / 11 |
| Kyushu–Okinawa | 1999–2008 | 78 | 13 / 53 / 35 | 40 / 60 / 0 |
| Kyushu–Okinawa | 2009–2017 | 72 | 14 / 47 / 39 | 29 / 69 / 1 |

| Region | Period | Prefecture-years | D50 left / observed / right, % | D10 left / observed / right, % |
| --- | --- | --- | --- | --- |
| Kyushu–Okinawa | 2018–2026 | 53 | 11 / 66 / 23 | 34 / 64 / 2 |

*Left, threshold already reached at the first sampled period; observed, reached within the sampling window; right, not reached by the last sampled period (including seasons whose structural curve never reaches the threshold). Overall, D50 was right-censored in 64% and left-censored in 7% of prefecture-years.

**Table S4.** Exploratory simulation of the D50 procedure under horizontal shift and intensity decline (200 replicates per scenario)*

| Scenario | Horizontal shift, days/decade | Reference D50 trend, mean (SD) | Estimated D50 trend, mean (SD) | Error vs reference, mean (MCSE) | 95% CI contains reference, % (MCSE) | 95% CI covers horizontal shift, % (MCSE) | 95% CI excludes 0, % (MCSE) | Phase shift δ, mean (SD)† |
| --- | --- | --- | --- | --- | --- | --- | --- | --- |
| No change | 0 | −0.6 (1.9) | 0.1 (2.3) | 0.7 (0.08) | 99.5 (0.5) | 92.0 (1.9) | 8.0 (1.9) | −3.8 (2.2) |
| Advance only (horizontal −5 days/decade) | −5 | −4.8 (2.2) | −4.9 (2.5) | −0.1 (0.08) | 99.5 (0.5) | 88.5 (2.3) | 64.0 (3.4) | −6.8 (2.1) |
| Intensity decline only (≈33%/decade) | 0 | 15.9 (2.2) | 14.4 (2.5) | −1.5 (0.11) | 97.5 (1.1) | 0.0 (0.0) | 100.0 (0.0) | −9.2 (2.2) |
| Advance and intensity decline | −5 | 11.9 (2.1) | 9.5 (2.2) | −2.4 (0.10) | 84.5 (2.6) | 0.0 (0.0) | 99.5 (0.5) | −12.2 (1.7) |

*Data generated on the actual survey design (Supplementary Methods, section 4). Reference D50 trend: the same window censoring and Tobit regression applied to the latent D50 of the generating curves in each replicate (replicate-specific, not a fixed population parameter); because D50 depends on plateau seroprevalence, an intensity decline delays the latent D50 without horizontal shift. The estimate uses a penalized-likelihood approximation of Model A with the same derivation and second-stage regression (year-clustered SE); the coverage of the full Bayesian procedure was not evaluated. The proportion of intervals containing the reference is not a coverage probability in the usual sense; it was 84.5% when an advance and an intensity decline coexisted. MCSE, Monte Carlo standard error. †Phase-shift model from the earlier 25-replicate simulation (same generating model); biased toward earlier timing in all scenarios.

**Table S5.** Post hoc analyses of seasonal timing addressing censoring and horizontal shift

| ID | Analysis | Estimate (95% interval) |
| --- | --- | --- |
| — | Prefectures with D50 right-censored in every year, median (range) of 200 draws; of 40 | 20 (14–23) |
| — | D50 trend, all prefectures / excluding fully censored prefectures, days/decade (UI) | −1.3 (−8.9 to 5.8) / −0.7 (−9.1 to 6.1) |
| — | D10 trend, all prefectures / excluding fully censored prefectures, days/decade (UI) | −0.3 (−5.5 to 6.4) / 0.6 (−9.3 to 7.8) |
| P2 | Probability that structural curve reaches 50% within the season, percentage points/decade (UI) | −1.1 (−6.7 to 4.1) |
| P2 | D50 trend among seasons reaching 50%, days/decade (UI)† | −1.6 (−8.7 to 4.6) |
| P3 | D50 trend, Kinki–Chugoku–Shikoku, days/decade (UI) | −2.9 (−10.0 to 4.6) |
| P3 | D50 trend, Kyushu–Okinawa, days/decade (UI) | −0.8 (−7.2 to 6.4) |
| P3 | D50 trend, western Japan (both regions), days/decade (UI) | −1.9 (−8.8 to 5.3) |
| P4 | Phase shift δ (exploratory), days/decade, profile likelihood (dispersion-scaled CI) | −1.2 (−5.5 to 2.5) |
| P4 | Phase shift δ (exploratory), year-block bootstrap CI (100 resamples)‡ | −19.9 to 4.7 |

UI, uncertainty interval (400 posterior draws for P2–P3, 200 for the censoring diagnostics); CI, confidence interval. Pearson dispersion of the phase-shift model 6.5. †Conditioning on reaching 50% may induce selection; descriptive. ‡Lower limit at the search boundary (−20 days/decade) in some resamples, indicating weak identification of δ; the phase-shift model is not used for inference.

**Table S6.** Biological lead time and available warning time between sentinel pig infection and human Japanese encephalitis, surveyed prefecture-years, 1999–2026 (100 of 104 cases with date information)*

| Measure | All cases with dates: median (IQR); n; % positive | Exact onset dates only: median (IQR); n; % positive |
| --- | --- | --- |
| Cases in surveyed prefecture-years | 100 | — |
| Structural curve value at estimated infection, median (IQR) | 0.42 (0.08 to 0.86) | — |
| Biological lead time from D50 − 7 days to infection, days | 27.4 (6.3 to 50.5); 63; 76% | 21.2 (−2.6 to 34.0); 23; 70% |
| Biological lead time from D10 − 7 days to infection, days | 45.3 (22.1 to 63.5); 90; 88% | 45.9 (23.5 to 55.9); 29; 90% |
| Available warning time after first observed ≥50%, days | 12.5 (−12.0 to 43.0); 84; 65% | 1.5 (−14.5 to 23.5); 26; 54% |
| Available warning time after first observed ≥10%, days | 34.0 (16.0 to 60.0); 97; 86% | 32.5 (3.2 to 46.5); 30; 80% |
| Cases where D50 was not reached | 37 of 100 | — |
| Cases in prefecture-years in which no sampled period reached 50% during the season | 16 of 100 | — |

*Infection date = onset − 10 days (15th of the month when only the month was recorded; for weekly-report cases, the report-week midpoint was used as a proxy onset date, which is later than the true onset). Date information: exact onset 30, onset month 43, report week 27 (Table S8). Lead-time analyses include 2026, whereas the primary human-case model covers 1999–2025. All intervals computed on calendar dates (D50/D10 converted from the seasonal scale; period ends at day 10, 20, or month end). Biological lead time subtracts 7 days from D50/D10 for the interval between infection and seroconversion. Available warning time runs from the end of the sampled 10-day period in which observed seroprevalence first reached the threshold, plus an assumed 7-day reporting delay, to symptom onset. % positive, proportion with a positive interval (pig signal preceding human event). IQR, interquartile range.

**Table S7.** Posterior predictive check with replicated data from the full Model A (300 draws)*

| Statistic | Observed | Replicated, median (95% interval) | P(replicate ≥ observed) |
| --- | --- | --- | --- |
| Pooled seroprevalence, Hokkaido–Tohoku, 1999–2008 | 2.6% | 2.5% (0.6% to 6.2%) | 0.49 |
| Pooled seroprevalence, Hokkaido–Tohoku, 2009–2017 | 1.3% | 2.8% (1.0% to 5.8%) | 0.94 |
| Pooled seroprevalence, Hokkaido–Tohoku, 2018–2026 | 0.2% | 3.2% (1.0% to 7.9%) | 1.00 |
| Cells with no positive pig, Hokkaido–Tohoku | 88.6% | 87.0% (82.0% to 92.1%) | 0.27 |
| Prefecture-years with any sampled period ≥50%, Hokkaido–Tohoku | 1.8% | 7.0% (2.6% to 13.6%) | 0.99 |
| Pooled seroprevalence, Kanto–Hokuriku–Chubu, 1999–2008 | 13.9% | 15.3% (10.5% to 21.6%) | 0.72 |
| Pooled seroprevalence, Kanto–Hokuriku–Chubu, 2009–2017 | 8.9% | 12.6% (8.8% to 16.9%) | 0.97 |
| Pooled seroprevalence, Kanto–Hokuriku–Chubu, 2018–2026 | 10.1% | 12.0% (8.2% to 16.5%) | 0.84 |
| Cells with no positive pig, Kanto–Hokuriku–Chubu | 63.7% | 63.8% (59.4% to 67.9%) | 0.51 |
| Prefecture-years with any sampled period ≥50%, Kanto–Hokuriku–Chubu | 31.0% | 35.6% (29.9% to 40.7%) | 0.94 |
| Pooled seroprevalence, Kinki–Chugoku–Shikoku, 1999–2008 | 36.8% | 39.9% (34.9% to 46.0%) | 0.88 |
| Pooled seroprevalence, Kinki–Chugoku–Shikoku, 2009–2017 | 36.3% | 38.6% (32.9% to 44.2%) | 0.78 |
| Pooled seroprevalence, Kinki–Chugoku– | 44.5% | 39.3% (32.1% to 45.5%) | 0.08 |

| Statistic | Observed | Replicated, median (95% interval) | P(replicate ≥ observed) |
| --- | --- | --- | --- |
| Shikoku, 2018–2026 | | | |
| Cells with no positive pig, Kinki–Chugoku–Shikoku | 38.6% | 35.3% (31.0% to 40.1%) | 0.09 |
| Prefecture-years with any sampled period ≥50%, Kinki–Chugoku–Shikoku | 74.4% | 71.8% (66.0% to 77.7%) | 0.20 |
| Pooled seroprevalence, Kyushu–Okinawa, 1999–2008 | 34.3% | 32.8% (26.6% to 40.5%) | 0.36 |
| Pooled seroprevalence, Kyushu–Okinawa, 2009–2017 | 30.1% | 33.9% (27.6% to 40.8%) | 0.88 |
| Pooled seroprevalence, Kyushu–Okinawa, 2018–2026 | 40.5% | 40.6% (33.9% to 48.4%) | 0.50 |
| Cells with no positive pig, Kyushu–Okinawa | 32.2% | 31.3% (26.6% to 36.2%) | 0.37 |
| Prefecture-years with any sampled period ≥50%, Kyushu–Okinawa | 80.3% | 76.4% (69.5% to 82.8%) | 0.11 |

*Replicates include newly generated autoregressive and observation-level terms (Supplementary Methods, section 4). Values of P near 0 or 1 indicate misfit; the model overpredicted seroprevalence in Hokkaido–Tohoku after 2008.

**Table S8.** Sources, date information, and place of infection for domestically acquired human Japanese encephalitis cases, Japan, 1999–2026

| Period | Source of counts | Source of timing | Cases | Exact onset date | Onset month only | Report week only | No date | Estimated place of infection recorded |
| --- | --- | --- | --- | --- | --- | --- | --- | --- |
| 1999–2002 | IDWR year-end cumulative counts (reporting prefecture) | IDWR weekly reports | 25 | 0 | 0 | 18 | 7 | 0 |
| 2003–2023 | Annual report case tables | Annual report case tables | 105 | 40 | 65 | 0 | 0 | 10 |
| 2024–2026* | IDWR year-end cumulative counts (reporting prefecture) | IDWR weekly reports | 15 | 0 | 0 | 15 | 0 | 0 |
| Total | | | 145 | 40 | 65 | 33 | 7 | 10 |
| Surveyed prefecture-years, 1999–2026 | | | 104 | 30 | 43 | 27 | 4 | 9 |
| Late-season outcome in prediction (40 prefecture-years with ≥1 case with onset | | | — | 9 | 22 | 9 | — | — |

| Period | Source of counts | Source of timing | Cases | Exact onset date | Onset month only | Report week only | No date | Estimated place of infection recorded |
|---|---|---|---|---|---|---|---|---|
| ≥September)† | | | | | | | | |

IDWR, Infectious Diseases Weekly Report. Cases without a recorded place of infection were assigned to the reporting prefecture. *2026 through epidemiologic week 27. †Number of prefecture-years by the date information of the case(s) defining the outcome; report-week outcomes occur only in 2024–2025. Undated cases (1999–2002) precede the evaluation period (2006–2025).

**Table S9.** Sensitivity analyses for the retrospective prediction of late-season human cases

| Analysis | Prefecture-years (events) | AUC, previous incidence + temperature | AUC, + pig indicators | Difference in AUC (95% CI) | Brier, + temperature | Brier, + pig indicators |
| --- | --- | --- | --- | --- | --- | --- |
| Primary (samples through July 31; 2006–2025) | 626 (40) | 0.73 | 0.68 | −0.05 (−0.13 to −0.002) | 0.057 | 0.058 |
| 20-day reporting delay (samples through July 20) | 626 (40) | 0.73 | 0.65 | −0.08 (−0.15 to −0.018) | 0.057 | 0.058 |
| Evaluation 2006–2023 (outcomes from onset data) | 576 (31) | 0.77 | 0.71 | −0.07 (−0.16 to −0.002) | 0.049 | 0.049 |

AUC, area under the receiver operating characteristic curve; CI by prefecture-cluster bootstrap.

### Supplementary Figures

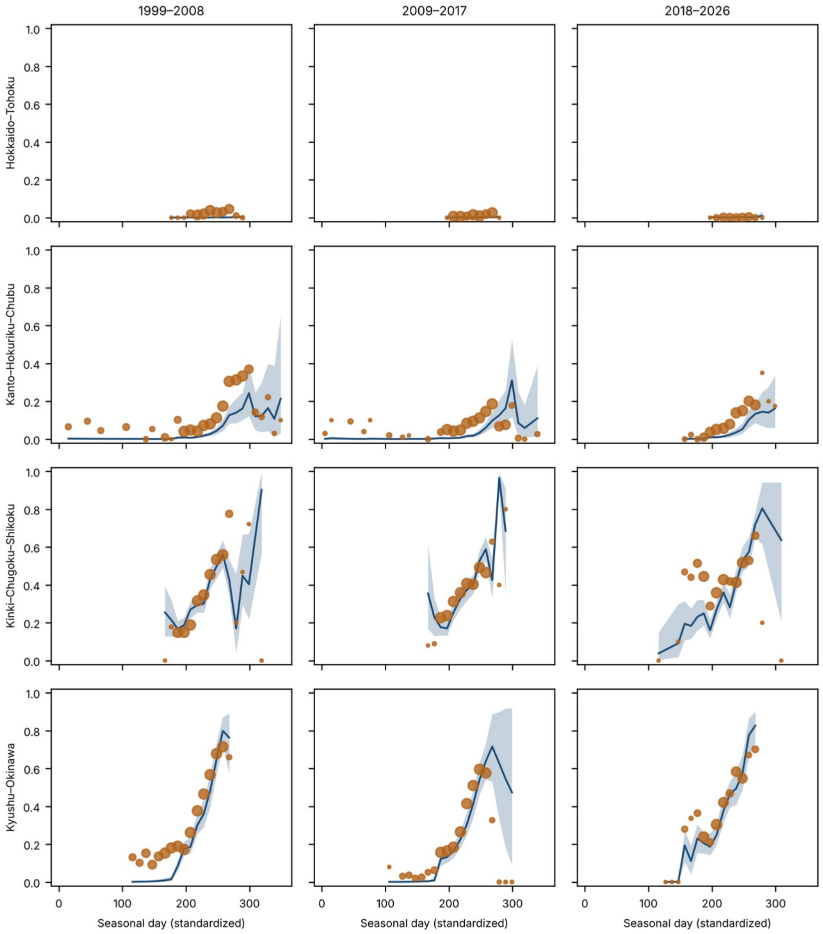


**Figure S1.** Observed seroprevalence and structural curves of Japanese encephalitis virus hemagglutination-inhibition antibodies in sentinel pigs by region and period, Japan, 1999–2026. Points show observed seroprevalence pooled by 10-day period (area proportional to pigs tested); lines and shading show the mean and 95% interval of the structural curve from 200 posterior draws, evaluated at the observed prefecture-year-period cells and weighted by the number of pigs tested. The structural curve excludes the autoregressive and observation-level terms and is the quantity from which timing outcomes are derived; it is not a posterior predictive distribution (see Table S7).

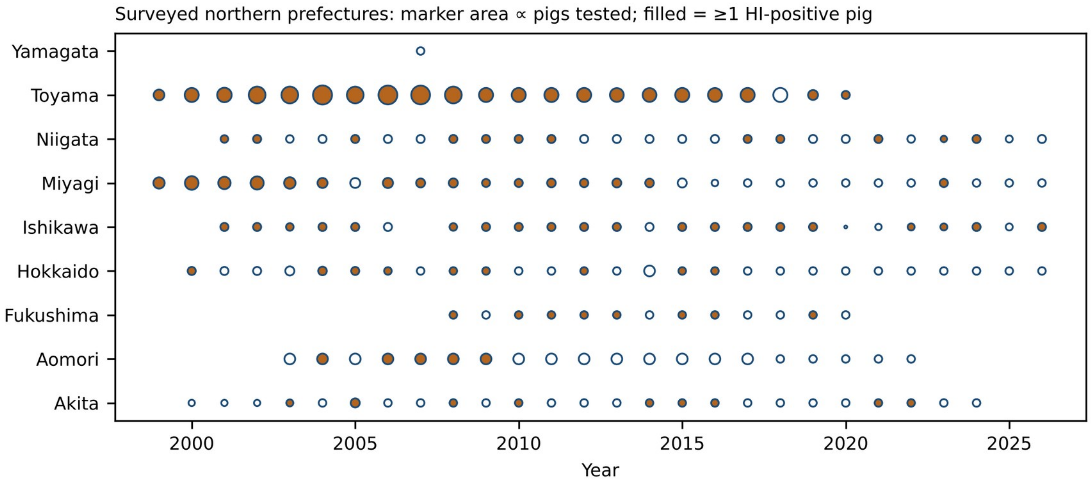


**Figure S2.** Surveillance of sentinel pigs in northern Japan (Hokkaido, Tohoku, and Hokuriku), 1999–2026. Each marker is a surveyed prefecture-year; marker area is proportional to the number of pigs tested, and filled markers indicate ≥1 hemagglutination-inhibition–positive pig.
